# Exclusion of immature granulocytes and detection of neutrophil exhaustion improves diagnostic specificity of neutrophil oxidative burst assay

**DOI:** 10.64898/2026.11.30.26369329

**Authors:** Ananyaa Srinivasan, Yuvaporn Sookpisal, Jean Oak, Aaron J. Wilk

**Affiliations:** Department of Pathology, Stanford University School of Medicine, Stanford, CA 94305, USA

## Abstract

The dihydrorhodamine (DHR)-based neutrophil oxidative burst assay is considered the gold standard assay for diagnosis of chronic granulomatous disease (CGD). However, its clinical utility is limited in the setting of acute illness or inflammation, where neutrophils from patients without CGD are known to partially lose oxidative burst capacity. We hypothesized that the physiologic loss of oxidative burst capacity in acute inflammation may be due to one of two mechanisms: 1) neutrophil exhaustion, which is associated with aberrant surface expression of PD-L1 or CD64 on mature neutrophils, or 2) myeloid left-shift, where neutrophil precursors without a fully intact oxidative burst response enter the circulation. Here, we describe a DHR neutrophil oxidative burst assay that includes a flow cytometry panel that enables the detection of immature or exhausted neutrophils. We show that granulocytes acquire the oxidative burst response at the myelocyte stage and that patients with significant myeloid left-shift and without clinical or confirmatory genetic evidence of CGD frequently display abnormal oxidative burst responses when gating on total granulocytes. In these patients, we show that gating on CD10^+^CD16^+^ mature neutrophils abrogates this issue and consistently returns normal burst responses in patients without CGD. Additionally, we show that expression of PDL1 or CD64 by mature granulocytes is associated with decreased oxidative burst capacity in patients without CGD. Collectively, we present a convenient and generalizable approach to improve the diagnostic specificity of the DHR assay for CGD in the setting of acute illness.

## INTRODUCTION

Neutrophils are short-lived terminally differentiated innate immune cells that serve as an essential first line of defense against infection. A central mechanism of neutrophil-mediated microbial killing is the neutrophil oxidative burst, which is initiated upon activation and involves assembly of the NADPH oxidase (NOX2) on the phagosomal membrane (Chen and Junger 2012). Activation of the oxidative burst response occurs through physiologic recognition of pathogens or can be experimentally induced using pharmacologic agents such as phorbol 12-myristate 13-acetate (PMA), a protein kinase C agonist that activates NOX2 (Baggiolini and Wymann 1990). NOX2 catalyses the rapid generation of superoxide anions from oxygen, leading to the formation of downstream reactive oxygen species (ROS) including hydrogen peroxide and hypochlorous acid that mediate pathogen destruction (Paclet et al. 2022).

Loss-of-function mutations in the genes encoding NOX2 subunits result in chronic granulomatous disease (CGD), characterized by impaired ROS production and susceptibility to recurrent bacterial and fungal infections (Graham et al. 2007). Most cases of CGD are inherited in an X-linked recessive pattern due to mutations in the *CYBB* gene, which encodes the gp91phox subunit of NOX2. Autosomal recessive forms arise from mutations in the five genes (*CYBA*, *NCF1*, *NCF2*, *NCF4* and *CYBC1*) that encode the other components of the oxidase complex (Graham et al. 2007; Justiz-Vaillant et al. 2023).

The current gold-standard diagnostic assay for CGD is the flow cytometry-based dihydrorhodamine (DHR) assay. DHR is a membrane-permeable dye which, in the presence of reactive oxygen species, is converted to the fluorescent molecule rhodamine-123, which can be detected by flow cytometry (Prince et al. 2020; Yu et al. 2018), producing a quantitative single-cell measurement of oxidative burst capacity in terms of the mean fluorescence intensity (MFI) (O’Donovan et al. 2024; Prince et al. 2020). Absent DHR fluorescence in response to stimulation is associated with X-linked recessive CGD, while a partial loss of DHR fluorescence is associated with autosomal recessive CGD, and bimodal patterns are associated with carriers of X-linked CGD (**Figure 1A**).

**Figure 1:**
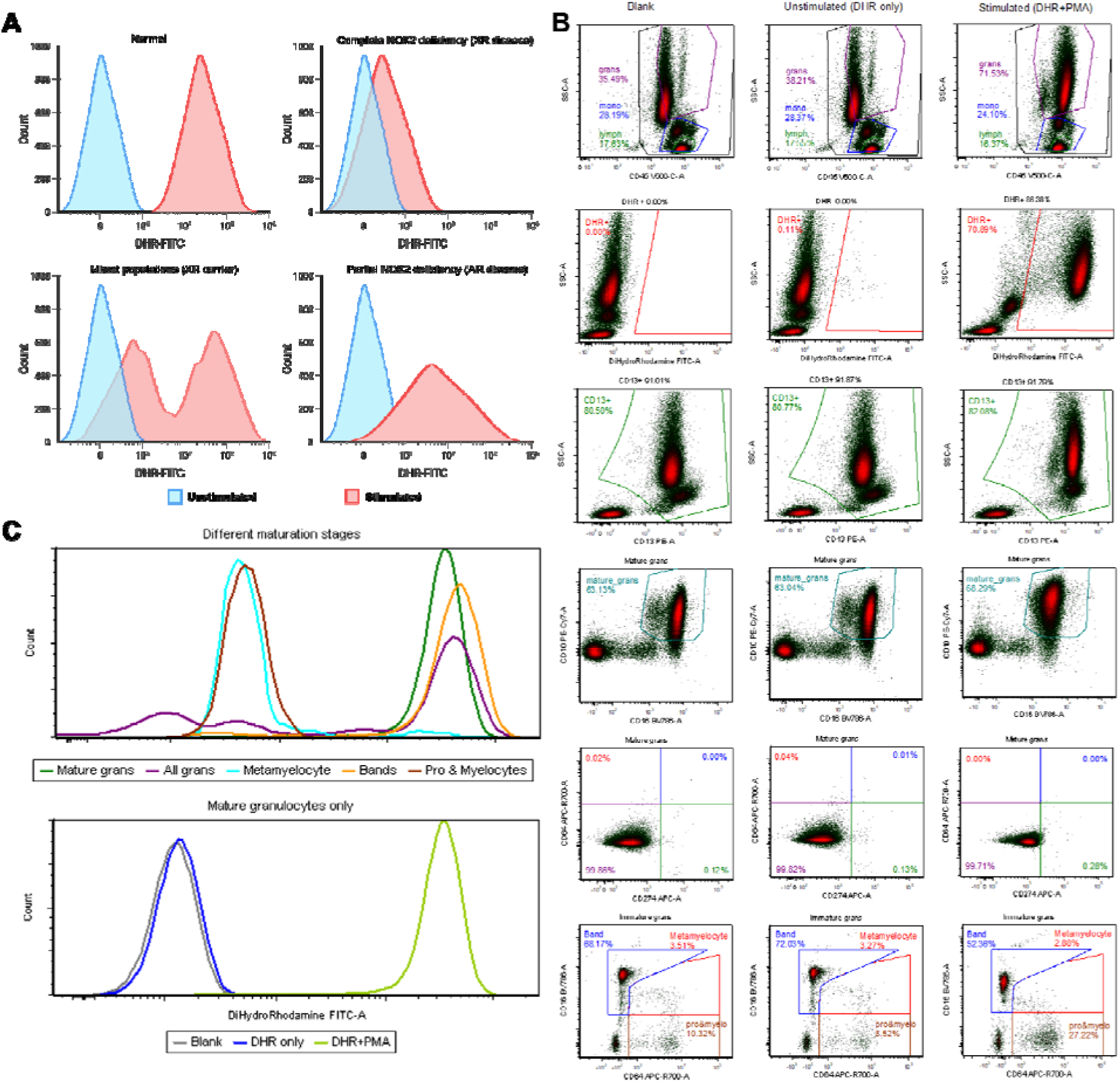
Combining the DHR oxidative burst assay with a cell surface panel to exclude immature granulocytes and detect neutrophil exhaustion. A) Schematic illustrating canonical DHR fluorescence patterns observed on a count versus MFI histogram. In healthy individuals, PMA stimulation produces a uniform rightward shift in DHR fluorescence, consistent with intact oxidative burst capacity. A bimodal distribution is characteristic of X-linked CGD carriers, in whom a subset of neutrophils expresses a non-functional CYBB allele due to skewed X-chromosome inactivation. A similar bimodal pattern may be observed in specimens with a left-shifted granulocyte compartment, where immature granulocytes lacking mature burst capacity dilute the DHR signal from functional neutrophils. Neutrophil exhaustion secondary to chronic illness, sepsis, or sustained inflammatory stress produces a partially reduced DHR signal that may be misinterpreted as partial NADPH oxidase deficiency or autosomal recessive CGD. B) Representative gating scheme applied to a normal peripheral blood specimen.

Despite its widespread adoption, the DHR assay has several important limitations, most notably during severe acute infections or systemic inflammatory episodes, when neutrophils partially lose their oxidative burst capacity (Ang et al. 2013). Severe inflammation induces emergency myelopoiesis, leading to the release of immature granulocytes from the bone marrow into the circulation, which may not have fully intact oxidative burst capacity (Paudel et al. 2022; Malengier-Devlies et al. 2021). These inflammatory states are also associated with the emergence of exhausted or dysfunctional neutrophil subsets. These subsets are associated with immunophenotypic changes, specifically with upregulation of PD-L1 (CD274) and retention of CD64 expression by mature neutrophils. Increased frequencies of these neutrophil subsets have been associated with heightened infection risk and poorer outcomes in patients with severe sepsis (Seree-Aphinan et al. 2020; Meghraoui-Kheddar et al. 2022; Verdonk et al. 2022; Mortaz et al. 2018). Thus, during sepsis and inflammatory stress, neutrophils may demonstrate reduced oxidative burst despite intact NOX2 genetics (Zhang et al. 2016; Kuchler et al. 2012). Collectively, these alterations can decrease overall DHR fluorescence and confound distinction between inherited NADPH oxidase deficiency and transient dysfunction in the setting of inflammation. The assay is further vulnerable to pre-analytical factors. Neutrophils are short-lived ex-vivo and delayed specimen processing leads to a rapid, time-dependent decline in DHR fluorescence that is not preventable by refrigeration. In healthy donor specimens, this decay can produce results that mimic those of X-linked CGD carriers or other NADPH oxidase defects (“Website,” n.d.).

Importantly, CGD is frequently included in the differential diagnosis of patients presenting with severe or atypical bacterial and fungal infections, suppurative adenitis, granulomatous inflammation, or very early onset inflammatory bowel disease (Winkelstein et al. 2000; O’Donovan et al. 2024). As a result, DHR testing is often ordered during the very episode of acute infection or inflammation that prompted clinical suspicion, which is the setting in which the assay is least reliable. A diagnosis of CGD carries significant management implications, including lifelong antimicrobial and antifungal prophylaxis and consideration of hematopoietic stem cell transplantation. An abnormal or equivocal DHR result therefore prompts confirmatory genetic testing while results obtained during acute illness may be non-diagnostic and sometimes require repeat testing after recovery, delaying diagnosis in patients with bona fide CGD.

We hypothesized that decreased oxidative burst responses during acute inflammation may be due to the emergence of immature or dysfunctional/exhausted granulocytes in peripheral blood, and therefore that detection or exclusion of these cells as part of the DHR assay could improve the diagnostic specificity of the assay. Here, we describe the development, optimization, and validation of a DHR-based neutrophil oxidative burst assay incorporating a surface antibody panel for the immunophenotypic detection of immature and dysfunctional granulocytes that we show enables the assay to be used reliably in the setting of acute inflammation.

## MATERIALS & METHODS

### Patients and specimens

This study was approved by the Stanford University Institutional Review Board. Peripheral blood specimens were collected from patients referred for clinical evaluation at Stanford Hospitals between November 2025 and April 2026. The study cohort comprised healthy controls, patients with myeloid left-shift on peripheral blood differential, and patients with clinical concern for chronic granulomatous disease. One patient with genetically confirmed X-linked recessive CGD was included.

Bone marrow aspirate specimens were obtained from patients undergoing diagnostic bone marrow evaluation, and the bone marrow specimens used in this study had no morphologic, immunophenotypic, or molecular evidence of hematolymphoid neoplasm. For the pre-analytical stability study, paired EDTA and sodium heparin specimens were collected from 6 patients and processed at 6, 12, 24, 48, and 72 hours after collection **(Supplementary Figure 1)**.

For the reference laboratory correlation study, 29 peripheral blood specimens were submitted in parallel to Cincinnati Children’s Hospital Medical Center. Patient demographic and clinical features were collected by chart review. All specimens were collected following standard venipuncture procedures and processed within 24 hours of collection except for pre-analytical stability studies as described above.

### Dihydrorhodamine neutrophil oxidative burst assay

Neutrophil oxidative burst was assessed using whole blood specimens collected at room temperature with a DHR-123 flow cytometry assay adapted from Pioch, et al. (Pioch and Blomgran 2022). The protocol incorporates PMA-stimulated DHR-123 oxidation, multicolor antibody staining (**Table 1**), and ammonia-based red blood cell lysis prior to acquisition on the BD FACSLyric. Optimal concentrations of DHR-123 and each antibody were determined through titration, and a compensation matrix was established prior to specimen analysis. A full list of reagents and a step-by-step protocol is included in the **Supplementary Materials**.

**Table 1:** Antibody specificities, fluorophores, clones, vendors, and titers used for DHR.

| Marker | Color | Clone | Vendor | Titer (uL) |
|---|---|---|---|---|
| CD45 | V500-C | 2D1 | BD | 3 |
| CD13 | PE | L138 | BD | 3 |
| CD10 | PE Cy7 | HI10a | BD | 3 |
| PDL1 | APC | PD-L1 | BC | 3 |
| CD64 | APC-R700 | MD22 | BD | 3 |
| CD16 | BV786 | 3G8 | BD | 5 |

### Flow cytometry immunophenotyping

All specimens were analyzed by a BD FACSLyric 12-color flow cytometry instrument (BD Biosciences, San Jose, CA). Six instruments were in use over the time frame of this study. Data analyses were performed by using FCS Express Software (De Novo Software, Pasadena, CA). At least 100,000 cells were collected per tube.

A sequential gating strategy was applied to all specimens. As a preliminary quality control step, doublets were excluded by gating on singlet cell populations using FSC-H versus FSC-A and SSC-H versus SSC-A plots, followed by removal of debris using SSC-A versus FSC-A. Acquisition stability was monitored against time using CD45 signal to detect fluidic instability, clogging, or air bubble introduction during sample collection (**Supplementary Figure 2**).

Dead cells were excluded by gating out 7-AAD-positive events, as non-viable neutrophils have reduced oxidative burst capacity and may falsely lower DHR readouts. The effect of specimen age on viability is shown in **Supplementary Figure 1**. Leukocytes were identified as CD45-positive events and further resolved into lymphocytes (bright CD45, low SSC), monocytes (intermediate CD45, intermediate/high SSC), blast cells (dim CD45 and low SSC) and granulocytes (dim CD45, high SSC) based on their distribution in the SSC-A vs CD45 plot.

Granulocytes were subdivided into mature and immature subsets using the antibody panel. Mature neutrophils were defined as CD13^+^CD10^+^CD64^−^CD45^+^CD16^+^ cells, consistent with a fully differentiated phenotype. Promyelocytes/myelocytes were defined as CD16^-^CD64^+^ granulocytes, metamyelocytes were defined as CD16^dim/positive^CD64^+^ granulocytes, and bands were defined as CD16^+^CD10^-^ granulocytes. For experiments involving bone marrow aspirates, antibodies for CD34 and CD117 were also included to resolve myeloblast and promyelocyte populations (see **Supplementary Table 1**). In these experiments, myeloblasts were defined as CD34^+^CD117^+^CD13^+^ events, promyelocytes as CD34^-^CD117^+^CD13^+^ events, and myelocytes as CD117^-^CD16^-^CD64^+^ granulocytes.

### Data visualization

Custom ggplot wrappers were used for all data visualizations other than flow cytometry data analysis. BioRender was utilized for diagrammatic illustrations.

## RESULTS

### Developing and validating a surface panel to detect immature granulocytes and correlates of neutrophil exhaustion

To design a surface antibody panel enabling the detection of immature, as well as exhausted, granulocytes, we included surface markers of various stages of neutrophil maturation. During granulopoiesis, maturing granulocytes display a stereotyped and dynamic cell surface immunophenotype. We selected CD13, CD64, CD16, and CD10 as a limited set of markers to capture the most commonly represented maturational stages that may circulate during emergency myelopoiesis (Wood et al. 2021). For instance, myelocytes have a CD13^dim-to-negative^CD64^+^ phenotype; through the metamyelocyte and band stage these cells acquire brighter CD13 expression, along with acquisition of CD16. Finally, mature neutrophils acquire expression of CD10. CD45, CD13, and side-scatter were used to identify all granulocytes, 7-AAD excluded non-viable cells from analysis, and mature granulocytes were defined as CD10^+^CD16^+^ granulocytes (**Figure 1B**).

A sequential gating strategy was applied to all specimens as described in the Methods, with DHR fluorescence analysis restricted to the mature neutrophil gate (**Figure 1B**). A total of 121 patients were included in this study, comprising 120 patients without CGD (64 of which showed a left-shifted granulocyte compartment), and one patient with genetically confirmed CGD.

### Immature granulocytes do not display a fully intact oxidative burst potential

To characterize neutrophil oxidative burst responses across the full spectrum of neutrophil maturation stages, we analyzed bone marrow aspirate specimens that contain all stages of neutrophil maturation. To do this, we added CD34 and CD117 to the antibody panel to identify myeloblast and promyelocyte populations. DHR fluorescence varied systematically across neutrophil maturation stages (**Figure 2A**). CD34-positive myeloblasts demonstrated the lowest DHR fluorescence under stimulated conditions, with signal increasing progressively through promyelocytes, myelocytes, metamyelocytes, and band neutrophils, reaching peak values in fully mature granulocytes. Both percentage DHR^+^ and DHR MFI increased progressively across maturation stages (**Figure 2B**).

**Figure 2.**
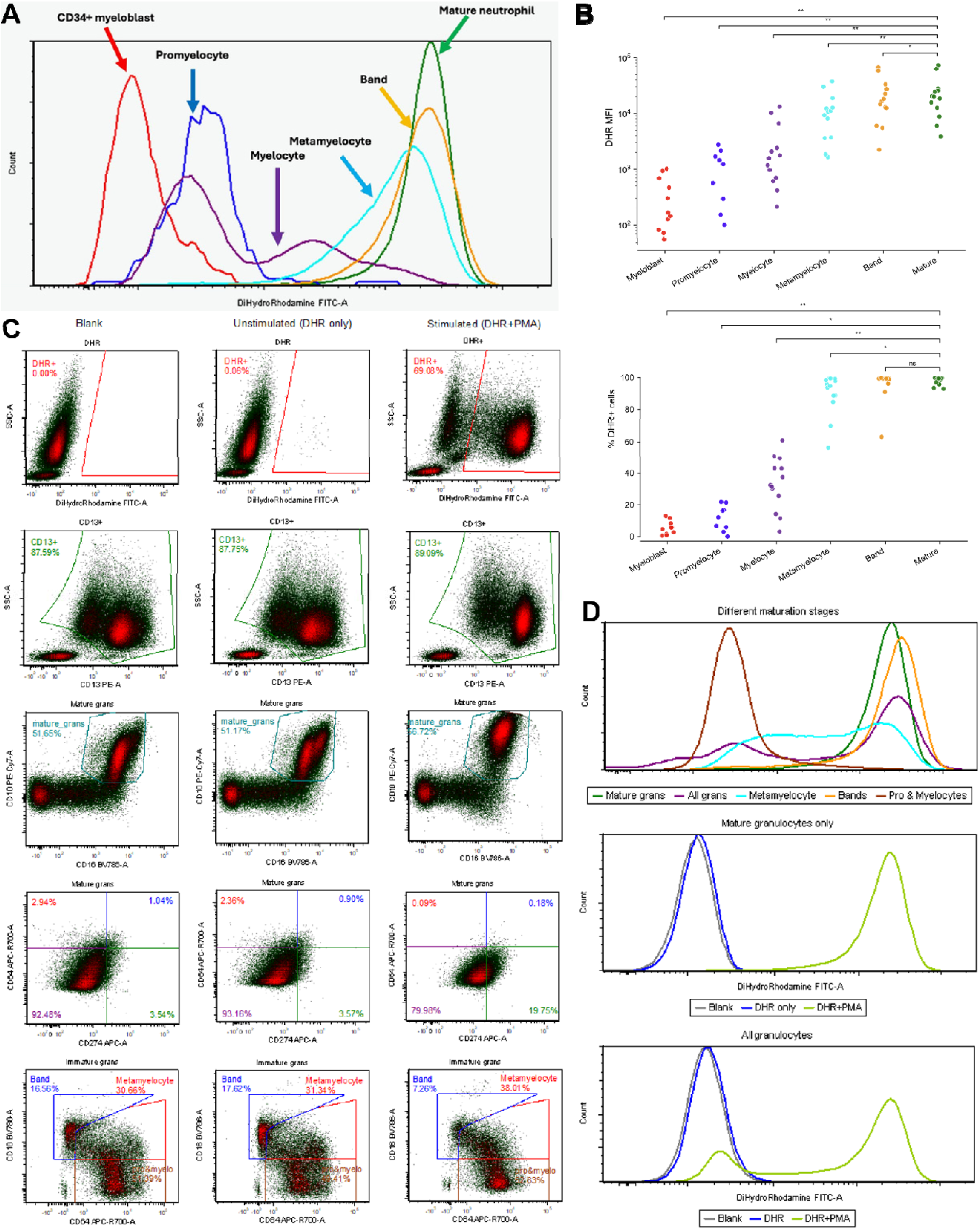
Oxidative burst capacity increases progressively with neutrophil maturation stage. **A)** Overlay DHR fluorescence histograms from bone marrow aspirate specimens under PMA-stimulated conditions, stratified by neutrophil maturation stage from CD34-positive myeloblasts through mature neutrophils. **B)** Summary of percentage DHR-positive cells and DHR MFI across neutrophil maturation stages from bone marrow aspirate specimens. Each dot represents one aspirate (n = 9–13 per stage; aspirates with fewer than 100 events in a maturation stage were excluded). Brackets indicate comparisons with mature neutrophils (paired Wilcoxon signed-rank test, Holm-adjusted; * p < 0.05, ** p < 0.01, ns not significant). **C)** Representative gating scheme and **D)** DHR fluorescence histograms from a left-shifted peripheral blood specimen with overlay histograms comparing total granulocyte gate and mature granulocyte gate DHR fluorescence under stimulated conditions.

The maturation-dependent relationship between granulocytes and DHR readouts was similarly observed in left-shifted peripheral blood specimens. Gating on a representative left-shifted peripheral blood specimen demonstrated a higher proportion of events positive for immature cell markers compared to a normal specimen (**Figure 2C**). DHR fluorescence histograms from left-shifted specimens demonstrated a left-shifted peak under stimulated conditions in the total granulocyte gate, reflecting reduced burst capacity attributable to the presence of immature granulocytes in circulation. Restriction to the mature granulocyte gate (CD16^+^CD10^+^ granulocytes) resolved this into a single positive peak, showing uniformly intact burst responses among mature neutrophils.

### Exclusion of immature granulocytes, and detection of exhausted granulocytes, improves the specificity of the DHR assay

We next assessed how gating to CD10^+^CD16^+^ mature granulocytes impacted the resolution of oxidative burst responses compared to traditional gating strategies based on CD45 and SSC alone. A total of 120 normal specimens were included in this analysis, comprising 64 patients with a myeloid left shift as demonstrated by manual differential and confirmed by flow cytometric analysis. We also included one patient with genetically-confirmed X-linked CGD in this analysis. A stimulation index (SI) was calculated by dividing the MFI of DHR for the DHR+PMA condition by the DHR MFI for the blank condition. This SI was calculated using gates on all granulocytes (defined as CD13^+^ events with high SSC), and on mature granulocytes (defined as CD13^+^CD10^+^CD16^+^ events). The percentage DHR^+^ in the DHR+PMA condition was also calculated. To assess the degree of neutrophil exhaustion or dysfunction, the MFI of PD-L1 and CD64 on mature granulocytes was calculated.

Mature granulocyte SI and total granulocyte SI were concordant across the majority of the cohort, with most specimens clustering along the line of identity (**Figure 3A-B**). In a subset of specimens, the mature granulocyte SI was higher than the total granulocyte SI, indicating that immature granulocytes with lower burst capacity were decreasing the total granulocyte SI. A similar pattern was observed for percentage DHR^+^ cells under stimulated conditions. Higher PD-L1 MFI and CD64 MFI on mature granulocytes were associated with lower SI and lower percentage DHR^+^ in both total granulocytes and mature granulocytes (**Figure 3A-B**).

**Figure 3.**
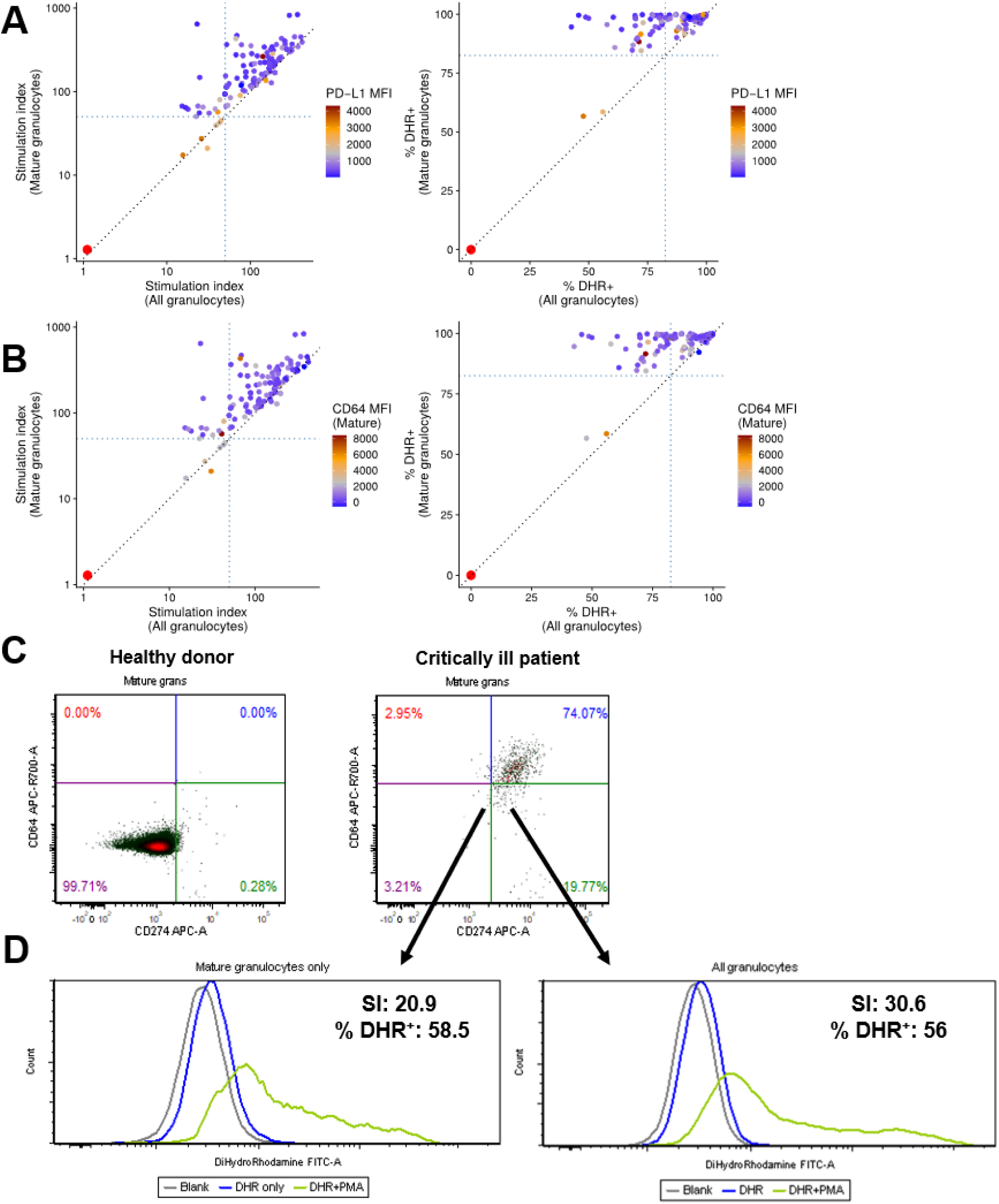
Detection of left-shifted or exhausted granulocytes improves DHR assay specificity. Scatter plots comparing stimulation index (SI) and percentage DHR^+^ cells between the total granulocytes and the mature granulocytes across 120 normal specimens and one patient with genetically-confirmed CGD, colored by **A)** PD-L1 MFI and **B)** CD64 MFI on mature granulocytes. The dashed lines indicate the normal assay thresholds (SI >50, %DHR^+^ >80%). The red dot represents the single patient with genetically confirmed X-linked recessive CGD. **C)** Representative CD64 versus PD-L1 (CD274) dot plots gated on mature granulocytes from a healthy donor and a critically ill patient, demonstrating elevated co-expression of the exhaustion markers CD64 and PD-L1 in the critically ill patient compared to the healthy donor. **D)** DHR fluorescence histograms from the critically ill patient comparing mature granulocytes and total granulocytes under blank, unstimulated (DHR only), and stimulated (DHR+PMA) conditions, showing a blunted oxidative burst response even among mature granulocytes, consistent with neutrophil exhaustion/dysfunction.

We next selected thresholds for SI and percentage DHR^+^ in order to maximize the sensitivity and specificity of reduced oxidative burst responses for the diagnosis of CGD. First, we defined an MFI of 2000 for CD64 and PD-L1 as the reference range for mature granulocytes as this MFI approximates the 95th percentile of both markers on normal specimens. Next, we selected the highest thresholds for mature granulocyte SI and percentage DHR^+^ that enabled perfect discrimination between specimens with CGD and specimens without CGD with non-elevated expression of CD64 or PD-L1. We therefore selected the thresholds of >50 SI and >80% for percentage DHR^+^ on mature granulocytes – any specimen without CGD falling below these thresholds had elevated CD64 or PD-L1 MFIs suggestive of neutrophil exhaustion. Notably, several specimens with PD-L1 MFI and CD64 MFI above 2000 maintained SI and percentage DHR^+^ values above the normal threshold (**Figure 3**). These thresholds enabled a sensitivity and specificity of 100% for specimens with non-elevated expression of CD64 and PD-L1.

### Clinical validation of the mature neutrophil gating strategy across diagnostic contexts

To assess the clinical accuracy of the assay, 29 peripheral blood specimens were submitted in parallel to reference laboratories that operate a validated neutrophil oxidative burst assay. The cohort comprised normal controls, patients with myeloid left-shift, and patients with clinical concern for CGD. One patient with genetically confirmed CGD was included. Given the limited availability of specimens from patients with CGD available for validation, seven day old refrigerated whole blood was additionally submitted as an iatrogenically suppressed positive control to simulate a defective oxidative burst response (n = 2). Discrepant results between the two assays were adjudicated by clinical correlation and concurrent genetic testing, reviewed by a pathologist. The Stanford assay demonstrated 100% sensitivity and 100% specificity, compared to 100% sensitivity and 85% specificity for the reference laboratory assay (**Table 2**).

**Table 2:** Contingency tables comparing the Stanford assay and reference laboratory assay against a composite gold standard of clinical suspicion and confirmatory genetic testing, across 29 peripheral blood specimens. The Stanford assay demonstrated 100% sensitivity and 100% specificity, compared to 100% sensitivity and 85% specificity for the reference laboratory assay owed to 4 specimens being falsely called as positive for clinical suspicion for CGD.

|  | **Stanford assay**<br>Clinical suspicion + genetic testing |  | **Reference lab**<br>Clinical suspicion + genetic testing |  |
| DHR result | Positive | Negative | Positive | Negative |
|---|---|---|---|---|
| Positive | 3 | **0** | 3 | **4** |
| Negative | 0 | 26 | 0 | 22 |
| Specificity | **100** |  | **85** |  |
| Sensitivity | 100 |  | 100 |  |

Four discrepant cases were identified. Three specimens from patients with significant leukoerythroblastosis were interpreted as abnormal by the reference laboratory and as normal studies by the Stanford assay. None of these patients had clinical concern for CGD, and the Stanford interpretation was considered as accurate by clinical correlation. In a fourth case, a patient with clinical suspicion for CGD with significant leukoerythroblastosis was reported by the reference laboratory as having an abnormal burst response suggestive of autosomal recessive CGD. The Stanford assay returned a normal result, which was confirmed by genetic testing showing no pathogenic variants associated with CGD (**Figure 4B**). In the single patient with genetically confirmed X-linked recessive CGD, the reference laboratory reported the result as consistent with autosomal recessive CGD. The Stanford assay suggested a complete absence of oxidative burst in mature neutrophils compatible with X-linked recessive CGD. Genetic testing identified a pathogenic variant in *CYBB*, confirming a diagnosis of X-linked recessive CGD, consistent with the Stanford assay interpretation (**Figure 4A**). The discrepancy between the reference laboratory SI and the Stanford total granulocyte SI may be attributable to differences in gating strategy and method of SI calculation.

**Figure 4.**
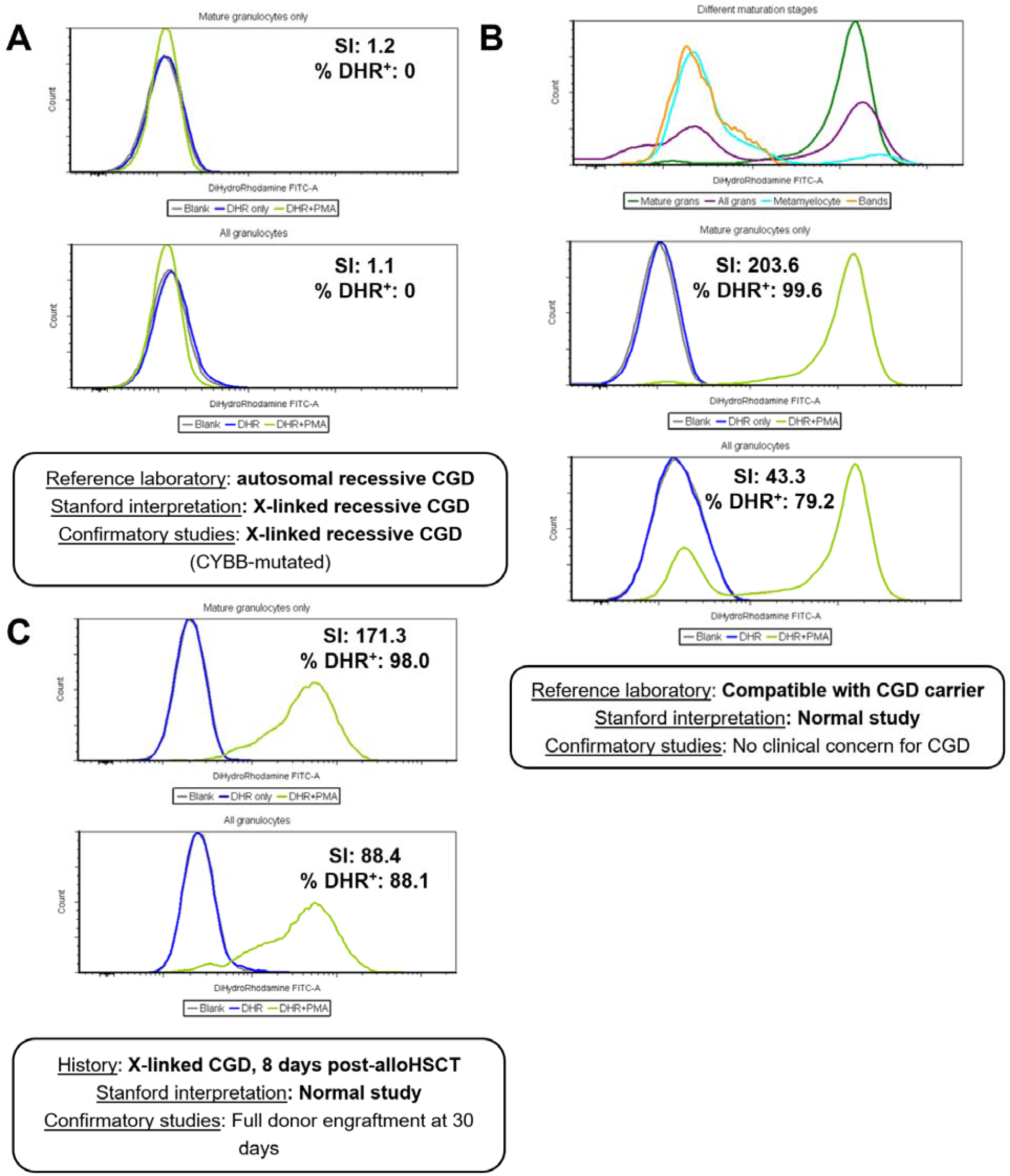
Clinical validation of the mature neutrophil gating strategy across diagnostic contexts. **A)** DHR fluorescence histograms comparing gating on total granulocytes vs mature neutrophils of a specimen from a patient with confirmed X-linked recessive CGD (*CYBB* pathogenic variant), previously analysed by ARUP. Green: DHR+PMA; blue: DHR unstimulated; grey: blank. **B)** Representative DHR fluorescence histograms from a specimen with significant leukoerythroblastosis, comparing gating on total granulocytes vs mature neutrophils under stimulated conditions. **C)** DHR fluorescence histograms from a patient with CGD collected one week following allogeneic haematopoietic stem cell transplantation, comparing gating on total granulocytes vs mature neutrophils under stimulated conditions.

Representative DHR fluorescence histograms from the leukoerythroblastosis specimens illustrate the basis for the discrepant interpretations (**Figure 4B**). Analysis of total granulocytes under stimulated conditions demonstrated a bimodal DHR fluorescence distribution, with a distinct DHR-negative granulocyte population after stimulation. Restriction to the mature neutrophil gate resolved this bimodal pattern into a single positive peak, confirming intact oxidative burst capacity in the mature neutrophil compartment. The non-bursting population observed in the total granulocyte gate therefore represented immature granulocytes lacking full burst capacity rather than a defect in the NOX2 pathway.

In addition to external reference laboratory validation, the assay was run on a whole blood specimen from a patient with a history of X-linked recessive CGD who underwent allogeneic haematopoietic stem cell transplantation, collected one week post-transplant. Analysis of total granulocytes under stimulated conditions showed a small bimodal DHR fluorescence pattern, which may be suspicious for partial chimerism and persistence of donor-derived neutrophils (**Figure 4C**). However, restriction to mature neutrophils eliminated the bimodal distribution and showed an intact burst response, compatible with engraftment. Subsequent chimerism testing showed full donor engraftment.

## DISCUSSION

In this study, we describe a DHR oxidative burst assay paired with a surface immunophenotyping panel that excludes immature granulocytes and flags immunophenotypic correlates of neutrophil exhaustion. Restricting the oxidative burst analysis to CD10 CD16 mature neutrophils resolved the spurious abnormal and bimodal patterns seen in specimens from patients with myeloid left-shift, and the assay showed 100% sensitivity and specificity against clinical and genetic correlation, compared with 100% sensitivity and 85% specificity for a reference laboratory assay. This gating scheme also correctly classified a genetically confirmed X-linked CGD case and an early post-transplant specimen that appeared to show partial chimerism by traditional gating strategies. Together, these findings show that the main sources of false-positive DHR results in acutely ill patients can be identified and, in the case of immaturity, removed by gating.

Additionally, we show through analysis of bone marrow specimens that oxidative burst capacity is acquired gradually during granulopoiesis. Burst potential first appears at the myelocyte stage and increases sequentially through the metamyelocyte and band stages, reaching its maximum in fully mature granulocytes. When immature cells circulate during emergency myelopoiesis, they add a non-bursting or weakly bursting population to granulocyte populations that would be identified in traditional CD45 vs. SSC gating. This produces a left-shifted peak or a bimodal histogram, which can mimic partial NADPH oxidase deficiency or an X-linked CGD carrier pattern. Gating on CD10 CD16 cells removes this population and returned normal burst responses in specimens from non-CGD patients with leukoerythroblastosis. Because this approach needs only two additional surface markers, it may be easily added to existing DHR workflows.

Exhaustion or dysfunction of mature neutrophils is more challenging to address. Higher PD-L1 expression, or retained CD64 expression, on mature granulocytes was associated with lower stimulation index and lower percentage DHR neutrophils after stimulation. Every non-CGD specimen that fell below our thresholds for stimulation index or percentage DHR positivity had increased PD-L1 or CD64 MFI above 2000. Unlike immaturity, these phenotypic changes affect the entire mature granulocyte population, so gating cannot remove them. Increased expression of these markers was not sufficient to impair the measured burst capacity, since several specimens with CD64 or PD-L1 MFI above 2000 retained normal responses. We therefore do not use these markers to exclude cells, and instead recommend repeat testing when the CD10 CD16 population shows an abnormal burst response together with increased CD64 or PD-L1 MFI, after the acute illness has resolved (**Table 2**). A reduced burst response without these features, as in the CGD patient in our cohort, supports a true NOX2 defect.

**Table 2.** Reporting parameters and clinical interpretation guide for the assay.

| **Reporting parameters** |  |  |  |
| SI (mature granulocytes) | %DHR+ (mature granulocytes) | CD64 or PD-L1 MFI | Interpretation |
|---|---|---|---|
| >50 | >80 | Any | Normal study |
| <50 | >80 | >2000 | Reduced oxidative burst with immunophenotypic evidence of neutrophil exhaustion or dysfunction. |
| <50 | >80 | <2000 | Broad peak of intermediate fluorescence without evidence of exhaustion or dysfunction. Suggestive of autosomal recessive CGD. |
| >50 | <80 | >2000 | Reduced %DHR+ with immunophenotypic evidence of neutrophil exhaustion or dysfunction. |
| >50 | <80 | <2000 | Bimodal fluorescence pattern on mature granulocytes without evidence of exhaustion or dysfunction. Suggestive of X-linked CGD carrier state. |
| <50 | <80 | >2000 | Absent oxidative burst with immunophenotypic evidence of neutrophil exhaustion or dysfunction. |
| <50 | <80 | <2000 | No oxidative burst detected without evidence of exhaustion or dysfunction. Suggestive of X-linked recessive CGD. |

This study has limitations. Only one patient with genetically confirmed CGD was available, and we did not evaluate autosomal recessive CGD or X-linked carriers, so the reporting framework for those categories has not been tested. Prospective validation in a larger multicenter cohort, including patients with the full range of CGD genotypes and critically ill patients with serial sampling, will be needed to confirm the thresholds and the retesting recommendation. Collectively, we show that restricting the analysis of the DHR response to mature neutrophils, combined with immunophenotypic assessment of exhaustion, offers a practical way to improve the specificity of CGD screening in critically ill patients.

## Data Availability

All data produced in the present study are available upon reasonable request to the authors.

## ACKNOWLEDGEMENTS

We thank Svetlana Yatsenko, Phil Cheng, William Karlon, Fernando Fierros, Miguel Ventura, and Nathan Taylor for assistance procuring specimens for assay validation. We thank the Flow Cytometry Laboratory staff at Stanford Health Care for technical assistance and instrument support. Schematic figures were created with BioRender.

## AUTHOR CONTRIBUTIONS

A.S. performed experiments and wrote the manuscript with input from all authors. Y.S. assisted with flow cytometry experiments. A.J.W. conceived of the work and designed experiments with input from J.O.

## ETHICS APPROVAL AND CONSENT TO PARTICIPATE

This study was carried out in accordance with The Code of Ethics of the World Medical Association (Declaration of Helsinki) for experiments involving humans, and was approved by the Stanford University Institutional Review Board (IRB).

