## Supplementary Information for "Exclusion of immature granulocytes and detection of neutrophil exhaustion improves diagnostic specificity of neutrophil oxidative burst assay"

*To whom correspondence should be addressed: awilk@stanford.edu


**This PDF file includes:**

Supplementary Table 1
Supplementary Figures 1-2
Materials and methods

### SUPPLEMENTARY INFORMATION

#### Materials and methods:

Reagents:

1. DHR-123: Abcam ab145260
2. PMA: Sigma-Aldrich P8139-1MG
3. DMSO: Sigma-Aldrich D2650-100mL
4. Lyse reagent: Ammonium chloride with 0.25% formaldehyde, made daily.
5. DPBS: Sigma D8537
6. 7-AAD: Sigma #A-9400

Method:

A. Stock solution preparation:

DHR-123 (5mg/ml):

1. Dissolve 2 mg DHR-123 powder (Abcam) in 400 µL DMSO to a final concentration of 5 mg/mL.
2. Aliquot into amber microcentrifuge tubes (5 µL or 10 µL per tube) and store at −20°C protected from light.

PMA (1 mg/mL):

1. Dissolve 1 mg PMA powder (Sigma-Aldrich) in 1 mL DMSO to a final concentration of 1 mg/mL.
2. Aliquot into amber microcentrifuge tubes (10 µL or 20 µL per tube) and store at −20°C protected from light.

B. Working solution preparation:

DHR-123 (2.5 µg/mL):

1. Prepare immediately before use.
2. Add 5 µL of DHR-123 stock solution to 10 mL PBS and mix thoroughly.
3. Store protected from light at room temperature until use.

PMA (0.6 µg/mL):

1. Prepare immediately before use.
2. Dilute 10 µL of PMA stock solution into 990 µL PBS to obtain a 10 µg/mL intermediate solution.
3. Dilute 60 µL of the 10 µg/mL intermediate solution into 940 µL PBS to obtain a final working concentration of 0.6 µg/mL.
4. Mix thoroughly and store at room temperature until use.

C. 7-AAD preparation:

1. Dissolve 1mg of 7-AAD in 200uL of Acetone.

2. Add 19.8mL of DPBS.
3. Make 1mL aliquots of this and store in −20°C to −80°C. These are stable for one year. Thawed aliquots are stable for 1 month at 1°C to 4°C. Protect from light.

D. Sample preparation and staining:

1. Label three tubes per specimen: blank, DHR (unstimulated), and DHR+PMA (stimulated).
2. Add 900 µL PBS to each tube.
3. Add 100 µL of whole blood to each tube.
4. Add 5 µL of DHR-123 working solution (final concentration 12.5 ng/mL) to the DHR and DHR+PMA tubes and mix gently.
5. Incubate all tubes for 15 minutes at 37°C protected from light.
6. Add 100 µL of PMA working solution (0.6 µg/mL) to the DHR+PMA tube and mix gently.
7. Incubate all tubes for a further 15 minutes at 37°C protected from light.
8. Add the antibody mixture (excluding 7-AAD) to all tubes, vortex briefly, and incubate for 20 minutes at room temperature protected from light.
9. Centrifuge all tubes for 4 minutes at 3500 RPM
10. Carefully aspirate or decant the supernatant without disrupting the cell pellet.
11. Add 6 mL of lyse reagent (ammonium chloride with 0.25% formaldehyde) to each tube and mix gently.
12. Incubate for 10 minutes at room temperature protected from light.
13. Centrifuge all tubes for 4 minutes at ×g.
14. Discard the supernatant and transfer the cell pellet to flow cytometry tubes.
15. Resuspend in 500 µL DPBS, add 20 µL 7-AAD, and mix gently.
16. Acquire samples immediately on the flow cytometer.

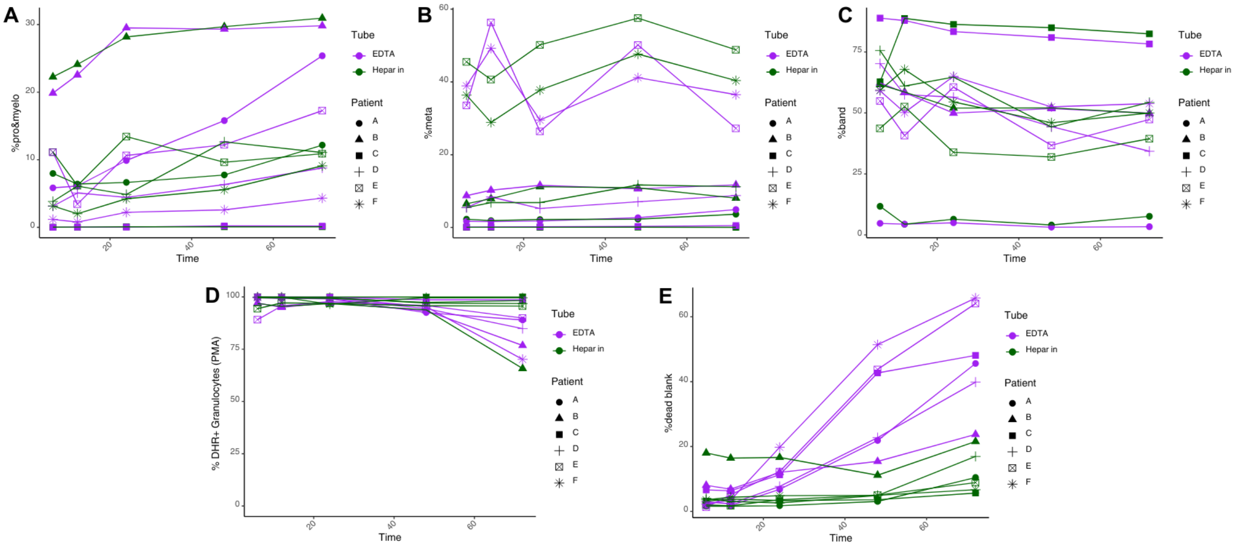


**Supplementary Figure 1. Pre-analytical stability studies of the DHR assay in EDTA and lithium heparin specimens.** Paired EDTA (purple) and heparin (dark green) whole blood specimens from six patients (A-F) were stored and processed at 6, 12, 24, 48, and 72 hours post collection. Percentage of promyelocytes and myelocytes **(A)**, metamyelocytes **(B)**, and bands **(C)** in the blank condition show that maturation stage proportions fluctuated across time points with no consistent difference between tube types. **D)** Percent $DHR^+$ granulocytes following PMA stimulation remained stable in both tube types through 48 hours, with variable decline in some specimens at 72 hours. **E)** The viability of dead cells in the blank condition remained comparable between tube tubes through 24 hours, after which dead cell fractions rose steeply in EDTA specimens, while heparin specimens remained lower and more stable.

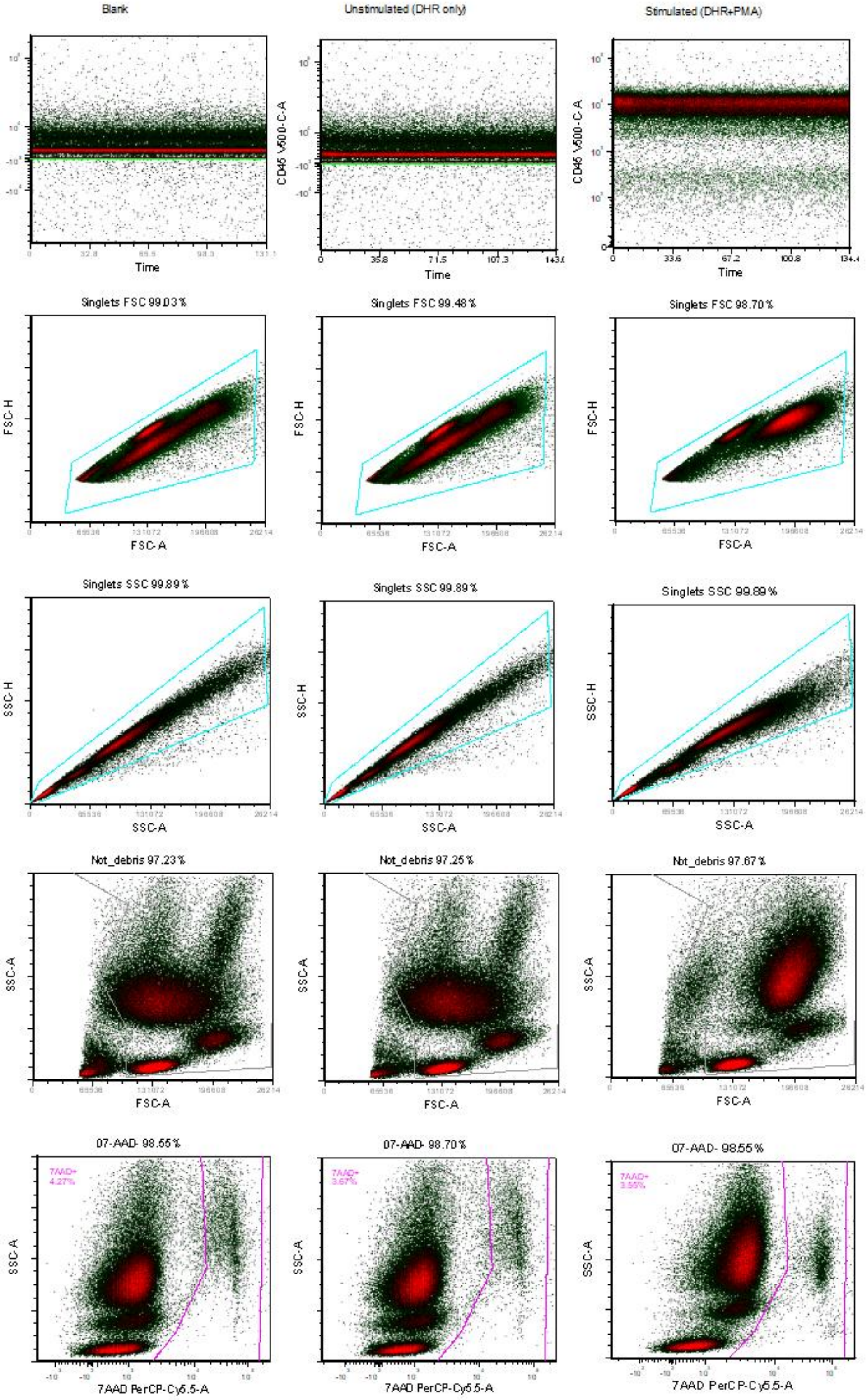


**Supplementary Figure 2: Quality control gating strategy applied prior to DHR analysis.**

Representative plots from a single specimen showing the sequential QC gating applied to the blank, unstimulated (DHR only), and stimulated (DHR+PMA) tubes. CD45 fluorescence versus time was monitored to assess acquisition stability and detect fluidic disruption during sample collection. Singlet populations were identified using FSC-H versus FSC-A and SSC-H versus SSC-A, followed by exclusion of debris using SSC-A versus FSC-A. Non-viable cells were excluded by gating out 7-AAD-positive events.

| **Marker** | **Color** | **Clone** |
| --- | --- | --- |
| CD34 | BV605 | 563 |
| CD117 | APC-Fire 750 | 104D2 |

**Supplementary Table 1.** Flow cytometry antibodies used for the DHR panel for bone marrow aspirates.
